# Depression characteristics and antidepressant prescribing: Sociodemographic inequalities in English primary care

**DOI:** 10.64898/2026.12.03.26369564

**Authors:** Nicoleta Sirbu, David Osborn, Joseph Hayes, Annie Jeffery

## Abstract

**Background:** Antidepressant prescribing in England varies considerably by GP-practice and sociodemographic group, however reasons for this are not clear.

**Aim:** To investigate the influence of (1) depression diagnosis, (2) depression chronicity, (3) fitness to work, on antidepressant prescribing, and whether this varies by age, sex, ethnicity, deprivation, and region.

**Method:** We performed a cross-sectional analysis using nationally representative primary care records for 102,906 adults with depression (diagnosed or symptoms). We used three multivariable logistic regression models to estimate the association between each depression characteristic and antidepressant prescribing. We tested sociodemographic variation using interaction tests and subgroup analysis.

**Results:** People with a depression diagnosis had 3.71-times higher odds (95% CI 3.55-3.88) of being prescribed antidepressants than those with symptoms (but no diagnosis). This association was strongest in people aged 70+ years and people from minoritised ethnic backgrounds. Longer durations of depression were associated with increasingly higher odds of antidepressant prescribing, with a people with a recorded duration of 12+ years having 2.91-times higher odds (2.75-3.09) than those whose first depression record was less than 1 year prior. These associations were weakest in North West and South Central regions, compared to London. People who were unfit to work had 1.32-times higher odds (1.25-1.40) of being prescribed an antidepressant compared to those who did not have a fitness to work note. This association was greatest in people from minoritised ethnic groups.

**Conclusions:** Increased mental health need is associated with antidepressant prescribing. However, this differs by demographic group, indicating inequalities in access to care.

## INTRODUCTION

Depression is a leading contributor to the global of burden of disease, affecting one in six individuals in the UK. ^1^ Antidepressants are an effective treatment option for depression and are recommended in the UK to treat depression that is moderate-to severe, chronic and/or impacts daily functioning.^2^ However, there are considerable disparities in the UK between who is and who isn’t prescribed an antidepressant. For example, antidepressant prescribing varies across sociodemographic groups, with higher prescribing rates reported among women, individuals from White ethnic backgrounds, and those living in certain geographical regions and less deprived areas. ^3,4^ Although antidepressant prescribing generally increases with age across European populations, the UK has particularly high prescribing rates among working-age adults (20 to 60 years), especially women, compared with other European countries. ^5^ These inequalities mirror mental health outcome inequalities, with worse outcomes often seen in the same groups who are less likely to receive treatment.^3,4^

One explanation is that differences in prescribing may be explained by genuine variations in mental health need, which is known to differ between sociodemographic groups.^6^ However, this is not currently known, and there may be alternative explanations, which instead reflect inequalities in access to care. For example, perceived variations of need can reflect institutional discrimination against certain demographic groups. ^7^ Also, mental health stigma and attitudes towards pharmaceutical treatment can influence acceptability of treatment and are known to differ between sociodemographic groups. ^8^ Understanding the influence of mental health need on antidepressant prescribing and whether this varies in different demographic groups is essential to ensuring equitable access to mental health care.

Our study investigated characteristics of depression recorded in primary care that may represent mental health need, and their association with antidepressant prescribing. Firstly, we looked at having a depression diagnosis compared to only symptoms recorded. We considered this to indicate both formal recognition of major depression by the prescribing clinician and higher levels of depression severity. Secondly, we looked at depression chronicity. Thirdly, we looked at the issuance of a “fitness for work note”, which indicates functional impairment. We hypothesised that individuals who had a depression diagnosis, chronic depression, and those receiving fitness for work notes (indicating functional impairment) would have higher odds of being prescribed an antidepressant. We also investigated the modifying effect of sex, age, ethnicity and social deprivation on the association between depression characteristics and antidepressant prescribing. We hypothesised that the associations between depression diagnosis, chronicity, functional impairment and antidepressant prescribing would be stronger among working-age adults (20 to 60 years), women, individuals from White ethnic backgrounds and those living in less deprived areas.

## METHODS

We performed a cross-sectional study using anonymised electronic health records (EHRs) from the UK’s Clinical Practice Research Datalink (CPRD). The CPRD includes data from approximately 60 million patients ^9^ and has been shown to be nationally representative.^10^ The CPRD consists of two databases, Gold and Aurum (based on EHR software provider) which we combined for this study. We included data from GP practices in England who consented to linkage to neighbourhood-level Index of Multiple Deprivation (IMD).

We included adults (age 18+) who were registered with their GP in the year 2017 and had a record of depression (diagnosis or symptoms) during this year (see Supplementary File A for clinical codes representing depression).

Our first exposure was the diagnosis of depression, distinguishing between people with a recorded diagnosis from those with only symptoms recorded in the years 2016-17. We chose this time frame as it accommodates the potential duration of a depressive episode, which can last up to 12 months. ^11^

Our second exposure was depression chronicity, defined as the number of years (prior to our study in 2017) since the first record of depression in the individual’s EHR. We categorised this as: less than 1 year, 1-5 years, 6-12 years, 13+ years.

Our third exposure was the issue of a “fitness for work” note, which is issued by a GP to declare a patient unfit or requiring adjustments to work ^12^ (see Supplementary File B for clinical codes representing fitness-for-work notes).

Our outcome was receipt of an antidepressant prescription. We included antidepressants that were licensed to treat depression in the UK at this time (Supplementary File C).

We included the following variables as potential confounders and effect modifiers: age, sex, socioeconomic status (IMD quintile – see Supplementary File D), ethnicity (Asian, Black, Mixed, Other and White), and geographic region, as potential confounders which have all been shown to be associated with antidepressant prescribing and our exposures. ^4–6^ Ethnicity was the only variable with missing data. Following previous studies,^13^ we classified missing ethnicity as White. Given that the CPRD is nationally representative in respect to ethnicity,^14^ we expected over 93% of those with missing ethnicity to be White. We assessed this assumption in two sensitivity analyses: a complete-case analysis and an analysis treating missing ethnicity as a separate category.

We used univariable logistic regression to model the effect of each exposure on our outcome of antidepressant prescribing. We then performed separate multivariable analyses for each exposure, adding the abovementioned confounders and a random effect to account for clustering by GP practice.

We tested for interactions between each exposure and the aforementioned effect modifiers. To account for the increased risk of a type I error when making multiple statistical tests, we performed a Bonferroni correction to determine statistical significance. As we performed 105 comparisons, we required a p-value of 0.00048 to demonstrate evidence of an interaction. If this was found, we performed a subgroup analysis.

We performed all analyses using Stata version 17 ^15^.

## RESULTS

We included 102,906 patients from 325 GP practices. The median age was 44 years (interquartile range (IQR) 30-56) and 64.9% of patients were female. The majority ethnicity was White (56.2%), followed by 37.3% with missing ethnicity. Full demographics characteristics, overall and stratified by depression characteristics are reported in Supplementary File E. Results of our main analyses are reported in Table 1, interaction tests and subgroup analyses are reported in Supplementary File F.

**Table 1:** Logistic and multivariable logistic regression results showing odds ratio for the association between antidepressant prescribing and each exposure.

| **Exposure** | **Receipt of antidepressant N(%)** | **Univariable analysis<br>OR (95%CI)** | **Multivariable analysis<br>OR (95%CI) †** |
|---|---|---|---|
| **Depression diagnosis** |  |  |  |
| **Symptoms only** | 23,541 (78.17%) | *Reference* | *Reference* |
| **Diagnosis** | 66,995 (92.04%) | 3.23 (3.11-3.35) | 3.71 (3.55-3.88) |
| **Duration of depression** |  |  |  |
| **Less than one year** | 18,013 (78.82%) | *Reference* | *Reference* |
| **1-5 years** | 25,273 (88.89%) | 2.15 (2.05-2.26) | 2.15 (2.04-2.26) |
| **6-12 years** | 20,813 (90.72%) | 2.15 (2.05-2.26) | 2.48 (2.35-2.63) |
| **13+ years** | 26,437 (92.18%) | 3.17 (3.00-3.34) | 2.91 (2.75-3.09) |
| **Fit note status** |  |  |  |
| **No fit note received** | 68,749 (87.25%) | *Reference* | *Reference* |
| **Fit note received** | 21,787 (90.37%) | 1.37 (1.31-1.44) | 1.32 (1.25-1.40) |

**† Odds ratio (OR) with 95% confidence interval (CI). The dependent variable in all models is the presence of an antidepressant prescription. The number of observations in all models is 102,906. In every Multivariable models are adjusted for age, sex, ethnicity, IMD and region.**

After adjusting for demographic confounders, patients who had a diagnosis of depression were 3.71 times more likely to receive an antidepressant than those who only had depression symptoms recorded (OR:3.71, 95% CI:3.55-3.88). The association between depression diagnosis and antidepressant prescribing was stronger in people aged 70+ (OR: 5.96, 95% CI: 5.14-6.90) and those from minoritised ethnic backgrounds (OR: 4.76, 95% CI: 4.14-5.46). The association was weaker in people aged 50 to 59 years (OR: 2.83, 95% CI: 2.53-3.16), living in in the North West (OR: 2.98, 95% CI: 2.62-3.40) and living the South East Coast (OR: 2.81, 95% CI: 2.50-3.18).

After adjusting for demographic confounders, we found that as depression chronicity increased, the odds of being prescribed an antidepressant also increased. Compared to patients who had their first record of depression for less one year ago, patients had 2.15 times higher odds of being prescribed an antidepressant if they had depression for 1-5 years (95% CI: 2.04-2.26); 2.48 times higher odds if they had depression for 6-12 years (95%, CI: 2.35-2.63); and 2.91 times higher odds if they had depression for 13+ years (95% CI: 2.75-3.09). The association between depression chronicity and antidepressant prescribing was stronger in people aged 70 years and over (OR for 13+ years compared to less than 1 year: 2.93, 95% CI: 2.50-3.44). There was some regional variation with the following regions demonstrating weaker associations between depression chronicity (depending on duration category) and antidepressant prescribing relative to London: North West, West Midlands, South West, South Central (see Table 3).

After adjusting for demographic confounders patients who received a fitness for work note had 1.32 times higher odds of being prescribed an antidepressant compared to those who did not receive a fitness for work note (95% CI: 1.25-1.40). The association between fitness for work notes and antidepressant prescribing was stronger in people from minoritised ethnic backgrounds (OR: 1.67, 95% CI: 1.47-1.97). The association was weaker in people from living in South Central (OR: 1.31, 95% CI: 1.14-1.50), and no longer evident in people living in the North West (OR: 1.14, 95% CI: 0.99-1.32) and South West of England OR: 1.12, 95% CI: 0.99-1.27).

Our sensitivity analyses to assess the impact of our missing data strategy for ethnicity produced consistent results with our main analyses, see Supplementary File G.

## DISCUSSION

Our study investigated the associations between depression characteristics and antidepressant prescribing in primary care and their variation across sociodemographic groups. A recorded depression diagnosis, longer depression duration and receipt of a fitness for work note were associated with higher odds of antidepressant prescribing. These associations varied by age, ethnicity and geographical region. The association with depression diagnosis was stronger among older adults and individuals from minoritised ethnic backgrounds, while depression chronicity was more strongly associated with prescribing among adults aged 70 years and over. The association with fitness for work notes was stronger among individuals from minoritised ethnic backgrounds.

A major strength of this study was its large, nationally representative sample, which enabled robust subgroup analyses across sociodemographic groups. Antidepressant prescribing was reliably captured through electronic primary care records. Although prescribing indications were unavailable, we restricted the sample to individuals with recorded depression diagnoses or symptoms and excluded low doses commonly used for neuropathic pain, increasing the likelihood that prescriptions were intended to treat depression.

We used the time since the first recorded depression entry as a proxy for chronicity, which may underestimate symptom duration before presentation. As help-seeking varies across sociodemographic groups, particularly among men and ethnic minorities,16,17 this may have obscured sex or ethnic differences in depression chronicity.

Fit notes were used as a proxy for work-related functional impairment, although we could not determine whether they were issued due to depression, treatment side effects or comorbidities. Employment status was also unavailable, meaning that unemployed, retired or informally employed individuals may not have required fit notes, potentially underestimating functional impairment in these groups.

Despite adjusting for age, sex, deprivation, region and ethnicity, residual confounding from comorbidities, social circumstances and patient or clinician preferences remains possible.

Finally, the cross-sectional design precludes establishing temporal relationships. For example, a depression diagnosis may have been recorded after antidepressant prescribing, while fit notes may have been issued to accommodate treatment-related side effects.

Consistent with UK clinical guidelines recommending antidepressants following diagnosis,^18^ individuals with a recorded depression diagnosis had higher odds of receiving antidepressants than those with symptoms alone. Depression chronicity was also associated with higher prescribing odds, aligning with NICE recommendations to continue treatment beyond the acute phase for recurrent or persistent depression.^18^ It is also in line with previous research showing an increase in long-term antidepressant therapies over recent years. ^19^

Patients receiving a fitness for work note, indicating that people receiving them were not well enough to work or needed adjustments to be made to work, were more likely to be prescribed antidepressants, than people who were not issued fitness to work notes. Obtaining a fit note might suggest high severity that may require immediate intervention, such as the prescription of antidepressants. Work-related stress is a recognised exacerbator of depression,^19^ making the intersection of fit notes and mental health particularly pertinent. The urgency to return to a functional work state could prioritise swift pharmacological solutions. However, not all patients are eligible for fit notes, as unemployed individuals would not require one.

We found that older adults (age 70+) required a depression diagnosis to start treatment more than any other age group. One explanation is the greater clinical caution exercised in treating older adults, who are more susceptible to side effects from antidepressants. Older individuals often present with multiple comorbidities, age-related physiological changes, are more likely to be prescribed multiple medications and are at increased risk of adverse effects such as hyponatraemia.^20^ Conversely, among people aged 50-59, the association between receiving a depression diagnosis and being prescribed antidepressants was weaker than in any other age group. This weak association may reflect that midlife patients are more likely to have longstanding depression^21^ and substantial use of antidepressants and other psychotropic medications, often in the context of multimorbidity,^22^ making prescribing less dependent on a newly recorded diagnosis. However, we cannot test this directly in our data, and this pattern requires further investigation.

The association between depression chronicity and antidepressant prescription was stronger among adults aged 70 years and over. Although the literature highlights that antidepressant initiation and treatment trajectories vary by age, with young adults (<40) showing distinct patterns of help-seeking and treatment uptake,^23^ evidence specific to UK primary care is limited. Further research is needed to understand why depression chronicity appears to have more influence on prescribing decisions in this age group.

Individuals from minority ethnic backgrounds were also more likely to require a formal depression diagnosis to be prescribed antidepressants compared to people from White ethnic backgrounds. This pattern aligns with previous literature showing that white individuals are generally more likely to receive antidepressants.^3^ Racial biases in clinical assessments and variations in patient-provider communication may contribute to disparities in antidepressant prescribing for minoritised groups. We speculate that symptoms of depression in minorities might often be undervalued or overlooked in the absence of a formal diagnosis. Minority ethnic groups may express depressive symptoms in ways that do not fully align with DSM-5 or other diagnostic tools which were developed for White, and cultures in the Global North^23^. This aligns with research emphasising the importance of cultural context in clinical interactions, including GPs’ attitudes, communication styles, and potential ethnic biases. ^24^

Additionally, functional impairment showed the strongest association with antidepressant prescribing in individuals from minoritised ethnic groups, which may reflect disparities in both healthcare access and occupational security. These groups often face systemic barriers to care, including reduced access, lower trust in healthcare providers, and greater stigma surrounding mental health.^16^ As a result, help-seeking behaviours may differ, with treatment more likely to be pursued or accepted when mental health issues directly impact work functioning and necessitate formal medical documentation, such as a fit note. In these cases, pharmacological treatment may be more readily accepted by both patients and clinicians as a pragmatic solution.

We also observed geographic inequalities for the influence of depression characteristics on antidepressant prescribing. However, we did not find differences according to local sociodemographic variation. Reasons for these regional differences should be explored in future research.

## Implications for research and practice

Our findings highlight the need to address sociodemographic disparities in antidepressant prescribing, particularly regarding ethnicity, age and regional variation. National prescribing guidelines and fit note policies should consider these differences to ensure equitable access to treatment. Improving GP awareness of potential diagnostic biases, especially among minoritised ethnic groups, may support fairer treatment decisions. Training to strengthen shared decision-making and recognition of depression severity is also warranted. Given the role of occupational pressures in prescribing, GPs should be supported in balancing clinical judgment with workplace expectations. Future research should explore patient and clinician perspectives to understand barriers to diagnosis and treatment. Longitudinal studies are needed to clarify the direction of causality between depression characteristics and treatment and examine how post-pandemic employment changes may affect mental healthcare delivery.

## Data Availability

Data are available following application to CPRD.

## ADDITIONAL INFORMATION

### Funding

No funding was received directly for this study.

AJ acknowledged funding obtained from UK Research and Innovation funding for the Population Mental Health consortium (grant no MR/Y030788/1) which is part of Population Health Improvement UK (PHI-UK), a national research network which works to transform health and reduce inequalities through change at the population level. AJ acknowledges funding obtained from UKRI Mental Health Platform [MR/Z000548/1] and MRC Grant Offer [UKRI3108]. JH and DO acknowledge funding from HDR UK DATAMIND hub, which is funded by the UK Research and Innovation (UKRI) [MR/W014386/1]. JH acknowledges funding from UKRI grant MR/V023373/1. JH and DO are supported by the University College London Hospitals NIHR Biomedical Research Centre and the NIHR North Thames Applied Research Collaboration. NS has no funding to disclose.

The funders as above had no role in study design, data collection, data analysis, data interpretation or writing of the report. The views expressed in this article are those of the authors and not necessarily those of any of the above funders.

### Ethical approval

The authors assert that all procedures contributing to this work comply with the ethical standards of the relevant national and institutional committees and with the Declaration of Helsinki. CPRD has overarching ethical approval from the NHS Health Research Authority Research Ethics Committee for the collection and release of anonymised patient data for observational research (REC reference: 05/MRE04/87). The study protocol was approved by CPRD’s Independent Scientific Advisory Committee (protocol number: 21_001648). As the study used anonymised patient data, individual patient consent was not required.

### Competing interests

JH has received consultancy fees from juli Health and the Wellcome Trust. He is a co-founder and shareholder of juli Health. juli Health has a patent pending. JH is a member of the *British Journal of Psychiatry* Editorial Board, but did not take part in the review or decision-making process of this paper. No other authors report declarations of interest.

## Acknowledgements

None

## Notes

### Author Declarations

The authors assert that all procedures contributing to this work comply with the ethical standards of the relevant national and institutional committees and with the Declaration of Helsinki. CPRD has overarching ethical approval from the NHS Health Research Authority Research Ethics Committee for the collection and release of anonymised patient data for observational research (REC reference: 05/MRE04/87). The study protocol was approved by CPRD's Independent Scientific Advisory Committee (protocol number: 21_001648).

