## Supplementary Files for "Depression characteristics and antidepressant prescribing: Sociodemographic inequalities in English primary care"

**SUPPLEMENTARY MATERIAL**

**Supplementary File A – Depression read codes**

Read codes are standardised clinical codes used in general practice electronic health records to record diagnoses, symptoms and other aspects of patient care. This codelist for depression was created by the UCL Division of Psychiatry Data Science team and reviewed by psychiatrists and general practitioners.

| **medcodeid** | **term** | **originalreadcode** | **cleansedreadcode** | **snomedctconceptid** | **snomedctdescriptionid** |
| --- | --- | --- | --- | --- | --- |
| 251629019 | H/O: depression | 1465 | 1465.00 | 161469008 | 251629019 |
| 407066012 | C/O - feeling unhappy | 1B17-2 | 1B17.12 | 272024005 | 407066012 |
| 1488626018 | Symptoms of depression | 1B1U | 1B1U.00 | 394924000 | 1488626018 |
| 1494612017 | Depressive symptoms | 1B1U-1 | 1B1U.11 | 394924000 | 1494612017 |
| 369915018 | Loss of interest | 1BP | 1BP..00 | 247753000 | 369915018 |
| 2548573012 | Loss of interest in previously enjoyable activity | 1BP0 | 1BP0.00 | 417523004 | 2548573012 |
| 369972011 | Loss of capacity for enjoyment | 1BQ | 1BQ..00 | 247796005 | 369972011 |
| 2164005017 | Depressed mood | 1BT | 1BT..00 | 366979004 | 490537016 |
| 2164009011 | Low mood | 1BT-1 | 1BT..11 | 366979004 | 490537016 |
| 983861000006115 | Sad mood | 1BT-2 | 1BT..12 | 366979004 | 490537016 |
| 369974012 | Loss of hope for the future | 1BU | 1BU..00 | 307077003 | 450255017 |
| 1650771000000113 | Suspected depression | 1JJ | 1JJ..00 | 473126001 | 2956111010 |
| 51590017 | Dysphoric mood | 1S40 | 1S40.00 | 30819006 | 51590017 |
| 294621000000118 | Depression resolved | 212S | 212S.00 | 196381000000100 | 294621000000118 |
| 1231868010 | Puerperal depression | 62T1 | 62T1.00 | 58703003 | 1231868010 |
| 1773563015 | Depression management programme | 8BK0 | 8BK0.00 | 401174001 | 1773563015 |
| 2533375017 | Patient given advice about management of depression | 8CAa | 8CAa.00 | 415044007 | 2533375017 |
| 300711000000119 | Referral for guided self-help for depression | 8HHq | 8HHq.00 | 199111000000100 | 300711000000119 |
| 2370061000000111 | Referral for depression self-help video | 8HHq0 | 8HHq000 | 923921000000104 | 2370061000000111 |
| 2391541000000115 | Referral for guided self-help for depression declined | 8IH52 | 8IH5200 | 933441000000101 | 2391541000000115 |
| 2534096013 | Depression annual review | 9H90 | 9H90.00 | 413972000 | 2534096013 |
| 2534092010 | Depression medication review | 9H91 | 9H91.00 | 413974004 | 2534092010 |
| 2534091015 | Depression interim review | 9H92 | 9H92.00 | 413973005 | 2534091015 |
| 2474715017 | On depression register | 9HA0 | 9HA0.00 | 413169006 | 2474715017 |
| 406881000000111 | Depression monitoring administration | 9Ov | 9Ov..00 | 713831000000108 | 1565071000000118 |
| 408521000000112 | Depression monitoring first letter | 9Ov0 | 9Ov0.00 | 717211000000107 | 1569751000000114 |
| 408541000000117 | Depression monitoring second letter | 9Ov1 | 9Ov1.00 | 716681000000100 | 1569231000000114 |
| 408561000000116 | Depression monitoring third letter | 9Ov2 | 9Ov2.00 | 716961000000102 | 1569511000000115 |
| 408581000000113 | Depression monitoring verbal invite | 9Ov3 | 9Ov3.00 | 717261000000109 | 1569801000000119 |
| 408601000000116 | Depression monitoring telephone invite | 9Ov4 | 9Ov4.00 | 716421000000103 | 1568971000000112 |
| 294081000000110 | Exception reporting: depression quality indicators | 9hC | 9hC..00 | 716111000000102 | 1568671000000117 |
| 999901000006113 | Excepted from depression quality indicators: Patient unsuita | 9hC0 | 9hC0.00 | 716831000000103 | 1569381000000116 |
| 999911000006111 | Excepted from depression quality indicators: Informed dissen | 9hC1 | 9hC1.00 | 715831000000109 | 1568391000000112 |
| 226411000000110 | Depression - enhanced services administration | 9k4 | 9k4..00 | 166291000000108 | 1154541000000116 |
| 226581000000119 | Depression - enhanced service completed | 9k40 | 9k40.00 | 166481000000107 | 1154701000000110 |
| 1680571000006118 | On full dose long term treatment depression - enh serv admin | 9kQ | 9kQ..00 | 361761000000106 | 681801000000113 |
| 681801000000113 | On full dose long term treatment for depression | 9kQ-1 | 9kQ..11 | 361761000000106 | 681801000000113 |
| 613791000006115 | Depressive psychoses | E11-2 | E11..12 | 35489007 | 59212011 |
| 401766011 | Single major depressive episode | E112 | E112.00 | 36923009 | 61590015 |
| 474171000006112 | Agitated depression | E112-1 | E112.11 | 83458005 | 138421012 |
| 642461000006116 | Endogenous depression first episode | E112-2 | E112.12 | 231499006 | 346972018 |
| 346972018 | Endogenous depression first episode | E112-3 | E112.13 | 231499006 | 346972018 |
| 441826016 | Endogenous depression | E112-4 | E112.14 | 300706003 | 441826016 |
| 294824018 | Single major depressive episode, unspecified | E1120 | E112000 | 36923009 | 61590015 |
| 294825017 | Single major depressive episode, mild | E1121 | E112100 | 79298009 | 131561018 |
| 294826016 | Single major depressive episode, moderate | E1122 | E112200 | 15639000 | 26507014 |
| 142541000006115 | Single major depressive episode, severe, without psychosis | E1123 | E112300 | 251000119105 | 2916281014 |
| 294828015 | Single major depressive episode, severe, with psychosis | E1124 | E112400 | 191604000 | 294828015 |
| 142521000006110 | Single major depressive episode, partial or unspec remission | E1125 | E112500 | 70747007 | 117520015 |
| 294831019 | Single major depressive episode, in full remission | E1126 | E112600 | 19527009 | 3304522019 |
| 294832014 | Single major depressive episode NOS | E112z | E112z00 | 36923009 | 61590015 |
| 182721000006111 | Recurrent major depressive episode | E113 | E113.00 | 268621008 | 401767019 |
| 410861011 | Endogenous depression - recurrent | E113-1 | E113.11 | 274948002 | 410861011 |
| 294836012 | Recurrent major depressive episodes, unspecified | E1130 | E113000 | 268621008 | 401767019 |
| 294837015 | Recurrent major depressive episodes, mild | E1131 | E113100 | 191610000 | 294837015 |
| 294838013 | Recurrent major depressive episodes, moderate | E1132 | E113200 | 191611001 | 294838013 |
| 182771000006112 | Recurrent major depressive episodes, severe, no psychosis | E1133 | E113300 | 764611000000100 | 1696221000000111 |
| 294840015 | Recurrent major depressive episodes, severe, with psychosis | E1134 | E113400 | 191613003 | 294840015 |
| 182801000006114 | Recurrent major depressive episodes,partial/unspec remission | E1135 | E113500 | 764691000000109 | 1696381000000115 |
| 294843018 | Recurrent major depressive episodes, in full remission | E1136 | E113600 | 191615005 | 294843018 |
| 294844012 | Recurrent depression | E1137 | E113700 | 191616006 | 294844012 |
| 294845013 | Recurrent major depressive episode NOS | E113z | E113z00 | 268621008 | 401767019 |
| 369982012 | Seasonal affective disorder | E118 | E118.00 | 247803002 | 369982012 |
| 294894013 | Atypical depressive disorder | E11y2 | E11y200 | 191659001 | 294894013 |
| 346973011 | Masked depression | E11z2 | E11z200 | 231500002 | 346973011 |
| 294917018 | Reactive depressive psychosis | E130 | E130.00 | 191676002 | 294917018 |
| 294918011 | Psychotic reactive depression | E130-1 | E130.11 | 191676002 | 294918011 |
| 138421012 | Agitated depression | E135 | E135.00 | 83458005 | 138421012 |
| 488211000006112 | Anxiety with depression | E2003 | E200300 | 231504006 | 346979010 |
| 675861000006113 | Neurotic depression reactive type | E204 | E204.00 | 87414006 | 144929012 |
| 882401000006115 | Reactive (neurotic) depression | E204-99 | E204.99 | 87414006 | 882401000006115 |
| 613781000006118 | Depressive personality disorder | E2112 | E211200 | 78667006 | 130532011 |
| 882421000006113 | Depressive personality | E2112-99 | E211299 | 78667006 | 882421000006113 |
| 525921000006119 | Brief depressive reaction | E290 | E290.00 | 192046006 | 295490019 |
| 295494011 | Brief depressive reaction NOS | E290z | E290z00 | 192046006 | 295490019 |
| 202561000006114 | Prolonged depressive reaction | E291 | E291.00 | 192049004 | 295495012 |
| 295535012 | Depressive disorder NEC | E2B | E2B..00 | 35489007 | 59212011 |
| 882671000006112 | Depression | E2B-98 | E2B..98 | 609311000000100 | 882671000006112 |
| 882681000006110 | Depression NOS | E2B-99 | E2B..99 | 609311000000100 | 882681000006110 |
| 295536013 | Postviral depression | E2B0 | E2B0.00 | 192079006 | 295536013 |
| 295537016 | Chronic depression | E2B1 | E2B1.00 | 192080009 | 295537016 |
| 959761000006118 | Loss of interest/involvement in activities/self-care | EMISCLO3 |  | 959761000006102 | 959761000006118 |
| 959741000006117 | Sadness/hopelessness/decreased self-esteem | EMISCSA2 |  | 959741000006101 | 959741000006117 |
| 1975981000006114 | Mild depressive episode, without somatic syndrome | EMISICD10\|F3200 |  | 1975981000006105 | 1975981000006114 |
| 1975991000006112 | Mild depressive episode, with somatic syndrome | EMISICD10\|F3201 |  | 1975991000006108 | 1975991000006112 |
| 1976021000006115 | Moderate depressive episode, without somatic syndrome | EMISICD10\|F3210 |  | 1976021000006104 | 1976021000006115 |
| 1976051000006112 | Moderate depressive episode, with somatic syndrome | EMISICD10\|F3211 |  | 1976051000006108 | 1976051000006112 |
| 1976211000006116 | Recurrent depressive disorder, current episode mild, without somatic syndrome | EMISICD10\|F3300 |  | 1976211000006100 | 1976211000006116 |
| 1976231000006110 | Recurrent depressive disorder, current episode mild, with somatic syndrome | EMISICD10\|F3301 |  | 1976231000006106 | 1976231000006110 |
| 1976251000006115 | Recurrent depressive disorder, current episode moderate, without somatic syndrome | EMISICD10\|F3310 |  | 1976251000006104 | 1976251000006115 |
| 1976271000006113 | Recurrent depressive disorder, current episode moderate, with somatic syndrome | EMISICD10\|F3311 |  | 1976271000006109 | 1976271000006113 |
| 1976411000006115 | Other recurrent mood affective disorders, recurrent brief depressive disorder | EMISICD10\|F3810 |  | 1976411000006104 | 1976411000006115 |
| 1976491000006113 | Mixed anxiety and depressive reaction | EMISICD10\|F4322 |  | 1976491000006109 | 1976491000006113 |
| 734561000006117 | Loss of interest | EMISLO1 |  | 734561000006101 | 734561000006117 |
| 1806431000006113 | Adjustment disorder with depressed mood | EMISNQAD51 |  | 57194009 | 95129017 |
| 1823881000006110 | Depression confirmed | EMISNQDE36 |  | 1823881000006106 | 1823881000006110 |
| 915541000006117 | Geriatric depression scale - 8 points | EMISNQGE10 |  | 915541000006101 | 915541000006117 |
| 915551000006115 | Geriatric depression scale - 9 points | EMISNQGE11 |  | 915551000006104 | 915551000006115 |
| 915561000006118 | Geriatric depression scale - 10 points | EMISNQGE12 |  | 915561000006102 | 915561000006118 |
| 915571000006113 | Geriatric depression scale - 11 points | EMISNQGE13 |  | 915571000006109 | 915571000006113 |
| 915581000006111 | Geriatric depression scale - 12 points | EMISNQGE14 |  | 915581000006107 | 915581000006111 |
| 915591000006114 | Geriatric depression scale - 13 points | EMISNQGE15 |  | 915591000006105 | 915591000006114 |
| 915601000006118 | Geriatric depression scale - 14 points | EMISNQGE16 |  | 915601000006102 | 915601000006118 |
| 915611000006115 | Geriatric depression scale - 15 points | EMISNQGE17 |  | 915611000006104 | 915611000006115 |
| 915521000006112 | Geriatric depression scale - 6 points | EMISNQGE8 |  | 915521000006108 | 915521000006112 |
| 915531000006110 | Geriatric depression scale - 7 points | EMISNQGE9 |  | 915531000006106 | 915531000006110 |
| 1995011000006112 | HoNOS (Health of the Nation Outcome Scales) for working age adults rating scale 7 - problems with depressed mood | EMISNQHO152 |  | 979581000000105 | 2491201000000111 |
| 1821311000006112 | Hopelessness | EMISNQHO52 |  | 307077003 | 1821311000006112 |
| 1956431000006111 | Keele ENHANCE trial - anxiety/depression | EMISNQKE196 |  | 1956431000006107 | 1956431000006111 |
| 1956441000006118 | Keele ENHANCE trial - anxiety/depression advice | EMISNQKE197 |  | 1956441000006102 | 1956441000006118 |
| 1956481000006112 | Keele ENHANCE trial - anxiety/depression verbal advice - alcohol | EMISNQKE200 |  | 1956481000006108 | 1956481000006112 |
| 1956491000006110 | Keele ENHANCE trial-anxiety/depresn verbal advice-managing mood | EMISNQKE201 |  | 1956491000006106 | 1956491000006110 |
| 1956501000006119 | Keele ENHANCE trial-anxiety/depression verbal advice-sleep habit | EMISNQKE202 |  | 1956501000006103 | 1956501000006119 |
| 1956531000006110 | Keele ENHANCE trial- anxiety/depression written advice - alcohol | EMISNQKE205 |  | 1956531000006106 | 1956531000006110 |
| 1956541000006117 | Keele ENHANCE trial-anxiety/depresn written advice-managing mood | EMISNQKE206 |  | 1956541000006101 | 1956541000006117 |
| 1956561000006118 | Keele ENHANCE trial - anxiety/depression - no f/up appt needed | EMISNQKE208 |  | 1956561000006102 | 1956561000006118 |
| 1956571000006113 | Keele ENHANCE trial- anxiety/depression- f/up nurse appt advised | EMISNQKE209 |  | 1956571000006109 | 1956571000006113 |
| 1956581000006111 | Keele ENHANCE trial- anxiety/depression - f/up nurse appt booked | EMISNQKE210 |  | 1956581000006107 | 1956581000006111 |
| 1956591000006114 | Keele ENHANCE trial - anxiety/depression - f/up GP appt advised | EMISNQKE211 |  | 1956591000006105 | 1956591000006114 |
| 1956601000006118 | Keele ENHANCE trial - anxiety/depression - f/up GP appt booked | EMISNQKE212 |  | 1956601000006102 | 1956601000006118 |
| 1956621000006111 | Keele ENHANCE trial-anxiety/depression- immediate advice from GP | EMISNQKE213 |  | 1956621000006107 | 1956621000006111 |
| 2017961000006113 | Keele INCLUDE study - anxiety/depression | EMISNQKE301 |  | 2017961000006109 | 2017961000006113 |
| 2019001000006116 | Keele STarT MSK score - anxious or low mood because of pain | EMISNQKE306 |  | 2019001000006100 | 2019001000006116 |
| 1839551000006116 | PHQ9 total score 5-9 (mild depression) | EMISNQPH33 |  | 1839551000006100 | 1839551000006116 |
| 1839561000006119 | PHQ9 total score 10-14 (moderate depression) | EMISNQPH34 |  | 1839561000006103 | 1839561000006119 |
| 1839571000006114 | PHQ9 total score 15-19 (moderately severe depression) | EMISNQPH35 |  | 1839571000006105 | 1839571000006114 |
| 1839581000006112 | PHQ9 total score 20-27 (severe depression) | EMISNQPH36 |  | 1839581000006108 | 1839581000006112 |
| 1008821000006112 | PHQ9 score - feeling down or depressed or hopeless | EMISNQPH8 |  | 1008821000006108 | 1008821000006112 |
| 2659601000000116 | Signposting to depression self-help group | ESCTSI25 |  | 1057351000000106 | 2659601000000116 |
| 376721000006114 | [X]Depressive episode | Eu32 | Eu32.00 | 35489007 | 486185019 |
| 426911000006111 | [X]Single episode of depressive reaction | Eu32-1 | Eu32.11 | 87414006 | 2951871015 |
| 426941000006110 | [X]Single episode of psychogenic depression | Eu32-2 | Eu32.12 | 87414006 | 2951871015 |
| 426971000006119 | [X]Single episode of reactive depression | Eu32-3 | Eu32.13 | 87414006 | 2951871015 |
| 296137015 | [X]Mild depressive episode | Eu320 | Eu32000 | 310495003 | 454082014 |
| 882811000006119 | Mild depression | Eu320-99 | Eu32099 | 430421000000104 | 882811000006119 |
| 296138013 | [X]Moderate depressive episode | Eu321 | Eu32100 | 310496002 | 454083016 |
| 882821000006110 | Moderate depression | Eu321-99 | Eu32199 | 465441000000108 | 882821000006110 |
| 401866015 | [X]Severe depressive episode without psychotic symptoms | Eu322 | Eu32200 | 310497006 | 454084010 |
| 223741000000112 | [X]Single episode major depression w'out psychotic symptoms | Eu322-2 | Eu32212 | 310497006 | 454084010 |
| 426991000006118 | [X]Single episode vital depression w'out psychotic symptoms | Eu322-3 | Eu32213 | 310497006 | 454084010 |
| 882831000006113 | Severe depression | Eu322-99 | Eu32299 | 397701000000102 | 882831000006113 |
| 401869010 | [X]Severe depressive episode with psychotic symptoms | Eu323 | Eu32300 | 191604000 | 294828015 |
| 426921000006115 | [X]Single episode of major depression and psychotic symptoms | Eu323-1 | Eu32311 | 191604000 | 294828015 |
| 426951000006112 | [X]Single episode of psychogenic depressive psychosis | Eu323-2 | Eu32312 | 191676002 | 294917018 |
| 426961000006114 | [X]Single episode of psychotic depression | Eu323-3 | Eu32313 | 191604000 | 294828015 |
| 426981000006116 | [X]Single episode of reactive depressive psychosis | Eu323-4 | Eu32314 | 191676002 | 294917018 |
| 213641000000111 | [X]Mild depression | Eu324 | Eu32400 | 310495003 | 213641000000111 |
| 1715771000006112 | [X]Major depression, mild | Eu325 | Eu32500 | 87512008 | 145089017 |
| 1715181000006114 | [X]Major depression, moderately severe | Eu326 | Eu32600 | 832007 | 2451016 |
| 1715781000006110 | [X]Major depression, severe without psychotic symptoms | Eu327 | Eu32700 | 75084000 | 124707013 |
| 1715191000006112 | [X]Major depression, severe with psychotic symptoms | Eu328 | Eu32800 | 73867007 | 122670017 |
| 1755901000006112 | Single major depressive episode, severe, with psychosis, psychosis in remission | Eu329 | Eu32900 | 755321000000106 | 1667601000000117 |
| 1755911000006110 | Recurrent major depressive episodes, severe, with psychosis, psychosis in remission | Eu32A | Eu32A00 | 755331000000108 | 1667611000000115 |
| 401871010 | [X]Other depressive episodes | Eu32y | Eu32y00 | 35489007 | 59212011 |
| 366561000006119 | [X]Atypical depression | Eu32y-1 | Eu32y11 | 191659001 | 294894013 |
| 426931000006117 | [X]Single episode of masked depression NOS | Eu32y-2 | Eu32y12 | 231500002 | 346973011 |
| 401872015 | [X]Depressive episode, unspecified | Eu32z | Eu32z00 | 35489007 | 486185019 |
| 376691000006116 | [X]Depression NOS | Eu32z-1 | Eu32z11 | 35489007 | 486184015 |
| 376711000006118 | [X]Depressive disorder NOS | Eu32z-2 | Eu32z12 | 35489007 | 486185019 |
| 423611000006111 | [X]Prolonged single episode of reactive depression | Eu32z-3 | Eu32z13 | 87414006 | 2951871015 |
| 359121000006116 | [X] Reactive depression NOS | Eu32z-4 | Eu32z14 | 87414006 | 2951871015 |
| 401873013 | [X]Recurrent depressive disorder | Eu33 | Eu33.00 | 191616006 | 294844012 |
| 424631000006119 | [X]Recurrent episodes of depressive reaction | Eu33-1 | Eu33.11 | 191616006 | 294844012 |
| 424641000006112 | [X]Recurrent episodes of psychogenic depression | Eu33-2 | Eu33.12 | 191616006 | 294844012 |
| 424651000006114 | [X]Recurrent episodes of reactive depression | Eu33-3 | Eu33.13 | 191616006 | 294844012 |
| 425751000006115 | [X]Seasonal depressive disorder | Eu33-4 | Eu33.14 | 247803002 | 369982012 |
| 425411000006110 | [X]SAD - Seasonal affective disorder | Eu33-5 | Eu33.15 | 247803002 | 369983019 |
| 296180012 | [X]Recurrent depressive disorder, current episode mild | Eu330 | Eu33000 | 310495003 | 454082014 |
| 296181011 | [X]Recurrent depressive disorder, current episode moderate | Eu331 | Eu33100 | 310496002 | 454083016 |
| 379781000006118 | [X]Endogenous depression without psychotic symptoms | Eu332-1 | Eu33211 | 300706003 | 441826016 |
| 396081000006116 | [X]Major depression, recurrent without psychotic symptoms | Eu332-2 | Eu33212 | 268621008 | 401767019 |
| 432511000006119 | [X]Vital depression, recurrent without psychotic symptoms | Eu332-4 | Eu33214 | 310497006 | 454084010 |
| 379771000006116 | [X]Endogenous depression with psychotic symptoms | Eu333-1 | Eu33311 | 73867007 | 122670017 |
| 424541000006111 | [X]Recurr severe episodes/major depression+psychotic symptom | Eu333-3 | Eu33313 | 28475009 | 47670016 |
| 424551000006113 | [X]Recurr severe episodes/psychogenic depressive psychosis | Eu333-4 | Eu33314 | 191613003 | 294840015 |
| 424671000006116 | [X]Recurrent severe episodes of psychotic depression | Eu333-5 | Eu33315 | 191613003 | 294840015 |
| 424681000006118 | [X]Recurrent severe episodes/reactive depressive psychosis | Eu333-6 | Eu33316 | 1086471000000103 | 2721771000000114 |
| 296198011 | [X]Recurrent depressive disorder, currently in remission | Eu334 | Eu33400 | 698957003 | 2981573016 |
| 296199015 | [X]Other recurrent depressive disorders | Eu33y | Eu33y00 | 191616006 | 294844012 |
| 401876017 | [X]Recurrent depressive disorder, unspecified | Eu33z | Eu33z00 | 191616006 | 294844012 |
| 398841000006119 | [X]Monopolar depression NOS | Eu33z-1 | Eu33z11 | 35489007 | 59212011 |
| 376741000006119 | [X]Depressive neurosis | Eu341-1 | Eu34111 | 78667006 | 130534012 |
| 376751000006117 | [X]Depressive personality disorder | Eu341-2 | Eu34112 | 1084061000000106 | 2716551000000112 |
| 399961000006118 | [X]Neurotic depression | Eu341-3 | Eu34113 | 78667006 | 130534012 |
| 419841000006116 | [X]Persistant anxiety depression | Eu341-4 | Eu34114 | 231504006 | 346979010 |
| 424561000006110 | [X]Recurrent brief depressive episodes | Eu3y1-1 | Eu3y111 | 40568001 | 67653019 |
| 398561000006117 | [X]Mixed anxiety and depressive disorder | Eu412 | Eu41200 | 231504006 | 346979010 |
| 398351000006110 | [X]Mild anxiety depression | Eu412-1 | Eu41211 | 231504006 | 346979010 |
| 376701000006116 | [X]Depressive conduct disorder | Eu920 | Eu92000 | 231542000 | 347030014 |
| 909681000006110 | [RFC] Depression | HNGNQRF13 |  | 909681000006106 | 909681000006110 |
| 1820771000006113 | PCL-C - Loss of interest in activities you used to enjoy: A little bit | JHCPC42 |  | 1820771000006109 | 1820771000006113 |
| 1820781000006111 | PCL-C - Loss of interest in activities you used to enjoy: Moderately | JHCPC43 |  | 1820781000006107 | 1820781000006111 |
| 1820791000006114 | PCL-C - Loss of interest in activities you used to enjoy: Quite a bit | JHCPC44 |  | 1820791000006105 | 1820791000006114 |
| 1820801000006110 | PCL-C - Loss of interest in activities you used to enjoy: Extremely | JHCPC45 |  | 1820801000006106 | 1820801000006110 |
| 1222477019 | [D]Postoperative depression | R007z-3 | R007z13 | 82218004 | 136373018 |

**Supplementary File B – Fit note read codes**

Read codes are standardised clinical codes used in general practice electronic health records to record diagnoses, symptoms and other aspects of patient care. This code list was created by Dr Annie Jeffery.

| MedCodeId | Term | OriginalReadCode | CleansedReadCode | Database |
| --- | --- | --- | --- | --- |
| 284744015 | Private sick cert-paid | 9D53 | 9D53.00 | Aurum |
| 284742016 | Private sick cert-no fee | 9D51 | 9D51.00 | Aurum |
| 251019010 | Sickness benefit | 13O1 | 13O1.00 | Aurum |
| 251020016 | Statutory sick pay | 13O2 | 13O2.00 | Aurum |
| 284743014 | Private sick cert-not paid | 9D52 | 9D52.00 | Aurum |
| 412067018 | Excess sick leave | 13JL-1 | 13JL.11 | Aurum |
| 284745019 | Private sickness cert. NOS | 9D5Z-z307 |  | Aurum |
| 397805011 | Sickness/invalidity benefit | 13O | 13O..00 | Aurum |
| 30221000000112 | Sickness certificates | 9K8-1 | 9K8..11 | Aurum |
| 20501000000119 | Statutory sick pay - staff | 995-2 | 995..12 | Aurum |
| 226031000000112 | Sick note generated from secondary care done by practice | 9DK | 9DK..00 | Aurum |
| 11701000000110 | Private sickness certificate | 9D5 | 9D5..00 | Aurum |
| 11361000000110 | LOC 2-sickness notification | 9C82 | 9C82.00 | Aurum |
| 11371000000115 | LOC 3-sickness payment record | 9C83 | 9C83.00 | Aurum |
| 950661000006115 | Sick leave | TRISDIS16 |  | Aurum |
| 1693801000006118 | LOC1/2/3-notific. of sickness | 9C8-z304 |  | Aurum |
| 1876851000006113 | Economic activity status - temp. sick/disabled | EMISNQEC7 |  | Aurum |
| 1876841000006111 | Economic activity status - perm. sick/disabled | EMISNQEC6 |  | Aurum |
| 2168601000000115 | Sickness certificate | 9K8 | 9K8..00 | Aurum |
| 251042015 | Sickness/invalid benefit NOS | 13OZ | 13OZ.00 | Aurum |
| 1817471000006110 | Sickness certificates | 9K8-z377 |  | Aurum |
| 284752017 | Forces sick on leave cert NOS | 9D7Z | 9D7Z.00 | Aurum |
| 1222126018 | Private sick cert NOS | 9D5Z | 9D5Z.00 | Aurum |
| 11761000000114 | Forces sickness on leave cert. | 9D7 | 9D7..00 | Aurum |
| 20481000000111 | Staff statutory sick pay admin | 995 | 995..00 | Aurum |
| 25181000000113 | LOC1/2/3- notific. of sickness | 9C8 | 9C8..00 | Aurum |
| 141281000006119 | Sickness benefit | 13O-4 | 13O..14 | Aurum |
| 764841000006111 | Forces sick cert-fee not paid | 9D71 | 9D71.00 | Aurum |
| 764851000006113 | Forces sick cert-receipt given | 9D72 | 9D72.00 | Aurum |
| 11932151000006112 | Referred for sickness absence management | EMISNQRE638 |  | Aurum |
| 32221000000111 | Sickness notification-of GP | 9C8-1 | 9C8..11 | Aurum |
| 1577621000006119 | Returned From Sick On Shore | CULDRRE2 |  | Aurum |
| 1583671000006119 | Bedded down/Sick on shore: Home/Remotely | TRIQQBE2 |  | Aurum |
| 946771000006116 | Medical inspection - return from 'sick at home' | TRIQQME16 |  | Aurum |
| 251097013 | Should have benefit | 13V7 | 13V7.00 | Aurum |
| 250873012 | Unfit for work | 13JJ | 13JJ.00 | Aurum |
| 251019010 | Sickness benefit | 13O1 | 13O1.00 | Aurum |
| 250929012 | Fit for work | 13JW | 13JW.00 | Aurum |
| 412082011 | Medically unfit for service | 13JQ-4 | 13JQ.14 | Aurum |
| 418915011 | Invalidity benefit | 13O-2 | 13O..12 | Aurum |
| 397805011 | Sickness/invalidity benefit | 13O | 13O..00 | Aurum |
| 12221000000118 | IB74 Incapacity benefit | 9DG | 9DG..00 | Aurum |
| 735851000000113 | Benefits agency reports unfit for work | 13JJ0 | 13JJ000 | Aurum |
| 972241000006116 | ** Fitness for work | TRIGPZZ75 |  | Aurum |
| 1730671000000110 | Fitness for work record status | 9l7 | 9l7..00 | Aurum |
| 1730771000000118 | Fitness for work duplicate statement issued | 9l72 | 9l72.00 | Aurum |
| 1730691000000114 | Fitness for work statement issued | 9l70 | 9l70.00 | Aurum |
| 1653701000000112 | eMED3 (2010) duplicate issued, not fit for work | 9D17 | 9D17.00 | Aurum |
| 1653741000000110 | eMED3 (2010) duplicate issued, may be fit for work | 9D18 | 9D18.00 | Aurum |
| 1653961000000113 | MED3 (2010) issued by hand, may be fit for work | 9D1A | 9D1A.00 | Aurum |
| 1653661000000118 | eMED3 (2010) new statement issued, may be fit for work | 9D16 | 9D16.00 | Aurum |
| 1595821000006116 | Reduced fitness (Mental Health) | TRICPMH54 |  | Aurum |
| 1842241000006114 | MED3 (2010) - expected duration unfit for work | EMISNQME60 |  | Aurum |
| 251042015 | Sickness/invalid benefit NOS | 13OZ | 13OZ.00 | Aurum |
| 1653351000000114 | eMED3 (2010) new statement issued, not fit for work | 9D15 | 9D15.00 | Aurum |
| 1653921000000117 | MED3 (2010) issued by hand, not fit for work | 9D19 | 9D19.00 | Aurum |
| 949751000006117 | Unfit for work | TRISDIS3 |  | Aurum |
| 34061000000119 | IB113 DLS Incapacity for work form received | 9DG3 | 9DG3.00 | Aurum |
| 34081000000111 | IB113 DLS Incapacity for work form paid | 9DG4 | 9DG4.00 | Aurum |
| 1979591000006116 | Socio-economic classification code (stop smoking): Sick or disabled and unable to work | EMISNQSO69 |  | Aurum |
| 250932010 | Time off work | 13JX | 13JX.00 | Aurum |
| 1009841000006113 | Adults with Incapacity (Scotland) Act 2000 | EMISNQAD1 |  | Aurum |
| 1009851000006110 | Patient has 'Adults with Incapacity Certificate' | EMISNQPA19 |  | Aurum |
| 1676601000006117 | Incapacity (Scotland) Act 2000 certificate | 9DM | 9DM..00 | Aurum |
| 1676611000006119 | Incapacity (Scotland) Act 2000 certificate issued | 9DM0 | 9DM0.00 | Aurum |
| 1627541000006119 | Subj cert auth issued Adults with Incapacity (Scot) Act 2000 | 13Im | 13Im.00 | Aurum |
| 1227783012 | [V]Issue of incapacity certificate | ZV680-3 | ZV68013 | Aurum |
| 30221000000112 | Sickness certificates | 9K8-1 | 9K8..11 | Aurum |
| 316641000000113 | SC2 self-certificate advised | 9DL0 | 9DL0.00 | Aurum |
| 316661000000114 | SC2 self certificate given | 9DL1 | 9DL1.00 | Aurum |
| 11931000000118 | SC1 self-certificate advised | 9DC1 | 9DC1.00 | Aurum |
| 11701000000110 | Private sickness certificate | 9D5 | 9D5..00 | Aurum |
| 1156491000000117 | MED5 certificate requested | 9D23-1 | 9D23.11 | Aurum |
| 1769621000006116 | MED3 (2010) certificate issued to patient | 9D1C | 9D1C.00 | Aurum |
| 11951000000113 | SC1 self certificate given | 9DC2 | 9DC2.00 | Aurum |
| 305671000000113 | SC2 - self-certificate administration | 9DL | 9DL..00 | Aurum |
| 25251000000113 | SC1 - self certificate admin. | 9DC | 9DC..00 | Aurum |
| 1769641000006111 | MED3 (2010) certificate issued - recommend phased return to work | 9D1E | 9D1E.00 | Aurum |
| 12201000000110 | MED4 - issued to patient | 9DF0 | 9DF0.00 | Aurum |
| 12211000000112 | MED4 - duplicate issued | 9DF1 | 9DF1.00 | Aurum |
| 11551000000118 | MED3 - doctor's statement | 9D1 | 9D1..00 | Aurum |
| 1769631000006118 | MED3 (2010) certificate duplicate issued | 9D1D | 9D1D.00 | Aurum |
| 1653701000000112 | eMED3 (2010) duplicate issued, not fit for work | 9D17 | 9D17.00 | Aurum |
| 1653741000000110 | eMED3 (2010) duplicate issued, may be fit for work | 9D18 | 9D18.00 | Aurum |
| 1653961000000113 | MED3 (2010) issued by hand, may be fit for work | 9D1A | 9D1A.00 | Aurum |
| 1653661000000118 | eMED3 (2010) new statement issued, may be fit for work | 9D16 | 9D16.00 | Aurum |
| 1842241000006114 | MED3 (2010) - expected duration unfit for work | EMISNQME60 |  | Aurum |
| 1842251000006111 | MED3 (2010) - expected duration of amended duties | EMISNQME61 |  | Aurum |
| 1769621000006116 | MED3 (2010) certificate issued to patient | 9D1C | 9D1C.00 | Aurum |
| 1918341000006115 | eMED3 (2010) not collected | EMISNQEM20 |  | Aurum |
| 12191000000113 | MED4 Doctors statement | 9DF | 9DF..00 | Aurum |
| 11591000000114 | MED3 - NOS | 9D1Z | 9D1Z.00 | Aurum |
| 11571000000110 | MED3 duplicate issued | 9D12 | 9D12.00 | Aurum |
| 1653351000000114 | eMED3 (2010) new statement issued, not fit for work | 9D15 | 9D15.00 | Aurum |
| 1653921000000117 | MED3 (2010) issued by hand, not fit for work | 9D19 | 9D19.00 | Aurum |
| 1769641000006111 | MED3 (2010) certificate issued - recommend phased return to work | 9D1E | 9D1E.00 | Aurum |
| 11561000000115 | MED3 issued to patient | 9D11 | 9D11.00 | Aurum |
| 11631000000114 | MED5 issued to patient | 9D21 | 9D21.00 | Aurum |
| 11641000000117 | MED5 - issued to patient | 9D21-z306 |  | Aurum |
| 1156491000000117 | MED5 certificate requested | 9D23-1 | 9D23.11 | Aurum |
| 1148561000000113 | MED5 statement requested | 9D23 | 9D23.00 | Aurum |
| 11681000000113 | MED6 - vague diagn stat to RMO | 9D3 | 9D3..00 | Aurum |
| 11621000000112 | MED5 - doctor's special stat. | 9D2 | 9D2..00 | Aurum |
| 11661000000116 | MED5 - NOS | 9D2Z | 9D2Z.00 | Aurum |
| 20491000000113 | SC1 - given to staff | 995-1 | 995..11 | Aurum |
| 11931000000118 | SC1 self-certificate advised | 9DC1 | 9DC1.00 | Aurum |
| 11691000000110 | RM7 - refer patient to RMO | 9D4 | 9D4..00 | Aurum |
| 11951000000113 | SC1 self certificate given | 9DC2 | 9DC2.00 | Aurum |
| 11961000000111 | SC1 self-certification NOS | 9DCZ | 9DCZ.00 | Aurum |
| 25251000000113 | SC1 - self certificate admin. | 9DC | 9DC..00 | Aurum |
| medcode | desc |  |  |  |
| 11821 | SC1 - self certificate admin. |  | 9DC..00 | Gold |
| 30556 | SC1 self-certificate advised |  | 9DC1.00 | Gold |
| 32388 | SC1 - given to staff |  | 995..11 | Gold |
| 52238 | SC2 - self-certificate administration |  | 9DL..00 | Gold |
| 56089 | SC1 self certificate given |  | 9DC2.00 | Gold |
| 57245 | SC1 self-certification NOS |  | 9DCZ.00 | Gold |
| 63715 | SC2 self-certificate advised |  | 9DL0.00 | Gold |
| 65965 | SC1 - patient self certificate |  | 9DC..11 | Gold |
| 95542 | SC2 self certificate given |  | 9DL1.00 | Gold |
| 51 | MED3 - doctor's statement |  | 9D1..00 | Gold |
| 2457 | MED3 issued to patient |  | 9D11.00 | Gold |
| 15529 | MED3 - NOS |  | 9D1Z.00 | Gold |
| 22083 | MED3 duplicate issued |  | 9D12.00 | Gold |
| 100978 | eMED3 (2010) duplicate issued, not fit for work |  | 9D17.00 | Gold |
| 101126 | eMED3 (2010) new statement issued, not fit for work |  | 9D15.00 | Gold |
| 101127 | eMED3 (2010) new statement issued, may be fit for work |  | 9D16.00 | Gold |
| 101188 | MED3 (2010) issued by hand, not fit for work |  | 9D19.00 | Gold |
| 101758 | MED3 (2010) issued by hand, may be fit for work |  | 9D1A.00 | Gold |
| 102172 | eMED3 (2010) duplicate issued, may be fit for work |  | 9D18.00 | Gold |
| 102354 | MED3 (2010) duplicate issued |  | 9D1D.00 | Gold |
| 102546 | MED3 (2010) issued to patient |  | 9D1C.00 | Gold |
| 102550 | MED3 (2010) issued - recommend phased return to work |  | 9D1E.00 | Gold |
| 60438 | MED5 - doctor's special stat |  | 9D2..11 | Gold |
| 100868 | MED5 statement requested |  | 9D23.00 | Gold |
| 104899 | MED5 certificate requested |  | 9D23.11 | Gold |
| 6291 | MED5 - doctor's special stat. |  | 9D2..00 | Gold |
| 8873 | MED5 issued to patient |  | 9D21.00 | Gold |
| 15307 | MED5 - NOS |  | 9D2Z.00 | Gold |
| 22777 | MED6 - vague diagn stat to RMO |  | 9D3..00 | Gold |
| 6850 | IB74 Incapacity benefit |  | 9DG..00 | Gold |
| 9063 | [V]Issue of incapacity certificate |  | ZV68013 | Gold |
| 12584 | IB113 DLS Incapacity for work form completed |  | 9DG1.00 | Gold |
| 18725 | IB113 DLS Incapacity for work form sent |  | 9DG2.00 | Gold |
| 19253 | IB113 DLS Incapacity for work form received |  | 9DG3.00 | Gold |
| 24402 | RM7 - refer patient to RMO |  | 9D4..00 | Gold |
| 55332 | IB113 DLS Incapacity for work form paid |  | 9DG4.00 | Gold |
| 66016 | Incapacity (Scotland) Act 2000 certificate |  | 9DM..00 | Gold |
| 66025 | Incapacity (Scotland) Act 2000 certificate issued |  | 9DM0.00 | Gold |
| 93671 | Subj cert auth issued Adults with Incapacity (Scot) Act 2000 |  | 13Im.00 | Gold |
| 3077 | Unfit for work |  | 13JJ.00 | Gold |
| 4691 | Private sickness certificate |  | 9D5..00 | Gold |
| 5863 | Report to benefits agency |  | 9EY3.00 | Gold |
| 6474 | Sickness benefit |  | 13O1.00 | Gold |
| 6507 | Report requested by benefits agency |  | 9EY4.00 | Gold |
| 6850 | IB74 Incapacity benefit |  | 9DG..00 | Gold |
| 7161 | Benefits agency reports fit for work |  | 13JW000 | Gold |
| 8868 | Sickness/invalidity benefit |  | 13O..00 | Gold |
| 15263 | Excess sick leave |  | 13JL.11 | Gold |
| 16997 | Sickness notification-of GP |  | 9C8..11 | Gold |
| 17039 | Sickness benefit |  | 13O..14 | Gold |
| 17579 | Invalidity benefit |  | 13O..12 | Gold |
| 19420 | Statutory sick pay |  | 13O2.00 | Gold |
| 19449 | Sick note generated from secondary care done by practice |  | 9DK..00 | Gold |
| 22430 | Provident assoc. benefit claim |  | 9E8..00 | Gold |
| 23902 | Private sick cert-no fee |  | 9D51.00 | Gold |
| 24017 | Private sick cert-paid |  | 9D53.00 | Gold |
| 24256 | Private sick cert NOS |  | 9D5Z.00 | Gold |
| 28176 | Medically unfit for service |  | 13JQ.14 | Gold |
| 38629 | Statutory sick pay - staff |  | 995..12 | Gold |
| 41109 | Sickness/invalid benefit NOS |  | 13OZ.00 | Gold |
| 45791 | Private sick cert-not paid |  | 9D52.00 | Gold |
| 60454 | Sickness notification-of GP |  | 9C8..12 | Gold |
| 71932 | Staff statutory sick pay admin |  | 995..00 | Gold |
| 72398 | LOC 3-sickness payment record |  | 9C83.00 | Gold |
| 101019 | Not receiving statutory sick pay |  | 13O2000 | Gold |
| 104159 | Sickness certificate |  | 9K8..00 | Gold |
| 105410 | Sickness certificates |  | 9K8..11 | Gold |
| 106226 | Fitness for work record status |  | 9l7..00 | Gold |
| 106253 | Fitness for work statement issued |  | 9l70.00 | Gold |
| 106313 | Fitness for work duplicate statement issued |  | 9l72.00 | Gold |
| 110060 | Benefits agency reports unfit for work |  | 13JJ000 | Gold |
| 8146 | Returned to work after illness |  | 13JP.11 | Gold |
| 13149 | Time off work |  | 13JX.00 | Gold |
| 15149 | Stopped work |  | 13J2.00 | Gold |
| 22770 | Advice not to work |  | ZG13300 | Gold |
| 25989 | Advice to refrain from work |  | ZG13311 | Gold |
| 106226 | Fitness for work record status |  | 9l7..00 | Gold |
| 106253 | Fitness for work statement issued |  | 9l70.00 | Gold |
| 106313 | Fitness for work duplicate statement issued |  | 9l72.00 | Gold |
| 110060 | Benefits agency reports unfit for work |  | 13JJ000 | Gold |

**Supplementary File C – List of antidepressants included this study**

SSRIs: Citalopram, escitalopram, fluoxetine, fluvoxamine, paroxetine, sertraline;

SNRIs: Duloxetine, venlafaxine;

TCAs: Amitriptyline (dosage >=50mg, as indicated for depression), amoxapine, clomipramine, dosulepin, oral doxepin, imipramine, lofepramine, maprotiline, nortriptyline (dosage >=50mg, as indicated for depression), trimipramine;

MAOIs: Isocarboxazid, phenelzine, tranylcypromine;

Atypical: Agomelatine, mianserin, mirtazapine, moclobemide, nefazodone, reboxetine, trazodone, tryptophan, vortioxetine.

**Supplementary File D: Index of Multiple Deprivation**

We used neighbourhood-level Index of Multiple Deprivation (IMD) from 2015, based on the location of the GP practice, to represent deprivation. The IMD is widely used in the UK and combines multiple forms of deprivation, including income, employment, health, education, housing, services, and the living environment. We categorised IMD based on national quintiles, with the first quintile representing the least deprived, and the fifth representing the most deprived.

For more information: <https://www.gov.uk/government/collections/english-indices-of-deprivation>

**Supplementary file E - Patient characteristics, stratified by depression diagnosis, duration and issuance of fitness for work note**

|  | Total sample | Depression diagnosis | | Duration of depression | | | | Receipt of fit note | |
| --- | --- | --- | --- | --- | --- | --- | --- | --- | --- |
|  |  | ***Depression diagnosis*** | ***Symptoms only*** | ***Less than 1 year*** | ***1 – 5 years*** | ***6 – 12 years*** | ***13+ years*** | ***Received fit note*** | ***No fit note*** |
| N (%) | 102,906 | 72,792 | 30,114 | 22,852 | 28,432 | 22,943 | 28,678 | 24,108 | 78,798 |
| Median, years (IQR) | 44 (30-56) | 43 (30-55) | 46 (33-59) | 34 (23-51) | 34 (25-48) | 43 (33-54) | 53 (45-63) | 42 (30-52) | 44 (31-58) |
| *p value* |  | *Reference* | *0.0001* | *Reference* | *0.0001* | | | *Reference* | *0.0001* |
| Sex  Male  Female | 36,077 (35.1%)  66,829 (64.9%) | 26,048 (35.8%)  46,744 (64.2%) | 10,029 (33.3%)  20,085 (66.7%) | 9,828 (43.0%)  13,024 (57.0%) | 10,958 (38.5%)  17,474 (61.5%) | 7,395 (32.2%)  15,548 (67.8%) | 7,896 (27.5%)  20,783 (72.5%) | 9,209 (38.2%)  14,899 (61.8%) | 26,868 (34.1%)  51,930 (65.9%) |
| *p value* |  | *Reference* | *<0.0001* | *Reference* | *<0.0001* | | | *Reference* | *<0.0001* |
| Ethnicity  Asian  Black  Mixed  Other  White  Missing | 3,350 (3.3%)  1,656 (1.6%)  996 (1.0%)  632 (0.6%)  57,853 (56.2%)  38,419 (37.3%) | 2,200 (3.0%)  1,071 (1.5%)  696 (1.0%)  447 (0.6%)  39,854 (54.7%)  28,524 (39.2%) | 1,150 (3.8%)  585 (1.9%)  300 (1.0%)  185 (0.6%)  17,999 (59.8%)  9,895 (32.9%) | 1,109 (33.1%)  570 (34.4%)  288 (28.9%)  176 (27.9%)  12,326 (21.3%)  8,383 (2n 1.8%) | 1,093 (32.6%)  505 (30.5%)  383 (38.5%)  231 (36.6%)  15,652 (27.1%)  10,568 (27.5%) | 668 (19.9%)  360 (21.7%)  189 (19.0%)  148 (23.4%)  13,462 (23.3%)  8,116 (21.1%) | 480 (14.3%)  221 (13.4%)  136 (13.7%)  77 (12.2%)  16,413 (28.4%)  11,352 (29.6%) | 947 (3.9%)  617 (2.6%)  342 (1.4%)  192 (0.8%)  15,140 (62.8%)  6,870 (28.5%) | 2,403 (3.1%)  1,039 (1.3%)  654 (0.8%)  440 (0.6%)  42,713 (54.2%)  31,549 (40.0%) |
| *p value* |  | *Reference* | *<0.0001* | *Reference* | *<0.0001* | | | *Reference* | *<0.0001* |
| IMD  Least deprived  Next least deprived  Middle  Next most deprived  Most deprived | 21,008 (20.4%)  20,964 (20.4%)  19,220 (18.7%)  20,988 (20.4%)  20,726 (20.1%) | 14,652 (20.1%)  15,094 (20.8%)  13,412 (18.4%)  14,986 (20.6%)  14,648 (20.1%) | 6,356 (21.1%)  5,870 (19.5%)  5,808 (19.3%)  6,002 (19.9%)  6,078 (20.2%) | 4,939 (21.6%)  4,695 (20.5%)  4,267 (18.7%)  4,788 (21.0%)  4,163 (18.2%) | 5,579 (19.6%)  5,701 (20.1%)  5,206 (18.3%)  5,998 (21.1%)  5,948 (20.1%) | 4,438 (19.3%)  4,573 (19.9%)  4,250 (18.5%)  4,638 (20.2%)  5,571 (24.3%) | 6,052 (21.1%)  5,995 (20.9%)  5,497 (19.2%)  5,564 (19.4%)  5,571 (19.4%) | 3,889 (16.1%)  4,488 (18.6%)  4,297 (17.8%)  5,466 (22.7%)  5,968 (24.8%) | 17,119 (21.7%)  16,476 (20.9%)  14,923 (18.9%)  15,522 (19.7%)  14,758 (18.7%) |
| *p value* |  | *Reference* | *<0.0001* | *Reference* | *<0.0001* | | | *Reference* | *<0.0001* |
| Region  North East  North West  Yorkshire and the Humber  East Midlands  West Midlands  East of England  South West  South Central  London  South East Coast | 937 (0.9%)  13,511 (13.1%)  2,619 (2.6%)  3,887 (3.8%)  15,160 (14.7%)  4,788 (4.7%)  18,262 (17.8%)  16,595 (16.1%)  14,560 (14.1%)  12,587 (12.2%) | 672 (0.9%)  9,295 (12.8%)  1,799 (2.5%)  3,338 (4.6%)  11,274 (15.5%)  3,744 (5.1%)  12,933 (17.8%)  13,105 (18.0%)  9,026 (12.4%)  7,606 (10.4%) | 265 (0.9%)  4.216 (14.0%)  820 (2.7%)  549 (1.8%)  3,886 (12.9%)  1,044 (3.5%)  5,329 (17.7%)  3,490 (11.6%)  5,534 (18.4%)  4,981 (16.5%) | 172 (0.8%)  2,573 (11.3%)  727 (3.2%)  936 (4.1%)  3,035 (13.3%)  937 (4.1%)  3,448 (15.1%)  3,587 (15.7%)  3,986 (17.4%)  3,451 (15.1%) | 271 (1.0%)  3,504 (12.3%)  870 (3.1%)  1,349 (4.7%)  4,093 (14.4%)  1,109 (3.9%)  5,043 (17.7%)  4,467 (15.7%)  4,163 (14.6%)  3,563 (12.5%) | 221 (1.0%)  3,180 (13.9%)  516 (2.2%)  756 (3.3%)  3,415 (14.9%)  1,117 (4.9%)  4,189 (18.3%)  3,691 (16.1%)  3,216 (14.0%)  2,642 (11.5%) | 273 (1.0%)  4,254 (14.8%)  506 (1.8%)  846 (2.9%)  4,617 (16.1%)  1,625 (5.7%)  5,582 (19.5%)  4,850 (16.9%)  3,195 (11.1%)  2,931 (10.2%) | 210 (0.9%)  3,282 (13.6%)  875 (3.6%)  1,036 (4.3%)  4,057 (16.8%)  1,237 (5.1%)  4,617 (19.2%)  3,961 (16.4%)  3,037 (12.6%)  1,796 (7.5%) | 727 (0.9%)  10,229 (13.0%)  1,744 (2.2%)  2,851 (3.6%)  11,103 (14.1%)  3,551 (4.5%)  13,645 (17.3%)  12,634 (16.1%)  11,523 (14.6%)  10,791 (13.7%) |
| *p value* |  | *Reference* | *<0.0001* | *Reference* | *<0.0001* | | | *Reference* | *<0.0001* |
| Number of GP practices | 325 | | | | | | | | |

**Supplementary file F - Subgroup analysis by demographic characteristics: Multilevel logistic regression results showing the association between depression characteristics and antidepressant prescribing predicting the odds ratio of antidepressant prescription**

| Depression diagnosis | | | | | | |
| --- | --- | --- | --- | --- | --- | --- |
| Moderating variable | **Depression status** | **Nr. of obs. †** | **Receipt of antidepressant N (%)** | **Multivariable analysis**  **OR (95%CI)††** | **Interaction**  **p-value (without adjustment)** | **Bonferroni adjusted p-value** |
| SEX |  |  |  |  |  |  |
| Males | Symptoms | 10,029 | 7,357 (73.36 %) |  |  |  |
|  | Diagnosis | 26,048 | 23,534 (90,35%) |  | Reference | Reference |
| Females | Symptoms | 20,085 | 16,184 (80.58%) |  |  |  |
|  | Diagnosis | 46,744 | 43,461(92,04%) |  | P=0.538 | P=1.000 |
| AGE |  |  |  |  |  |  |
| 18 to 39 (years) | Symptoms | 11,588 | 8,623 (74.41%) | Reference |  |  |
|  | Diagnosis | 38,026 | 31,041 (81.63%) | 3.56(3.28-3.86) | Reference | Reference |
| 40 to 49 (years) | Symptoms | 6,008 | 5,027 (83.67%) |  |  |  |
|  | Diagnosis | 14,865 | 13,887 (93.42%) |  | P=0.005 | P=0.525 |
| 50 to 59 (years) | Symptoms | 5,614 | 4,727 (84.20%) | Reference |  |  |
|  | Diagnosis | 13,338 | 12,468 (93.48%) | 2.83 (2.53-3.16) | P=0.0000 | P < 0.0005 |
| 60 to 69 (years)* | Symptoms | 3,230 | 2,560 (79.26%) |  |  |  |
|  | Diagnosis | 6,640 | 6,218 (93.64%) |  | P=0.510 | P=1.000 |
| 70+ (years) | Symptoms | 3,895 | 2,604 (66.85%) | Reference |  |  |
|  | Diagnosis | 5,717 | 5,375 (94.02%) | 5.96 (5.14-6.90) | P=0.0000 | P < 0.0005 |
| ETHNICITY |  |  |  |  |  |  |
| Minority | Symptoms | 2,220 | 1,314(59.14%) | Reference |  |  |
|  | Diagnosis | 4,414 | 3,806(86,23%) | 4.76(4.14-5.46) | P=0.0000 | P < 0.0005 |
| Majority | Symptoms | 27,894 | 22,228(79.69%) | Reference |  |  |
|  | Diagnosis | 68,378 | 63,189 (92.41%) | 3.59(3.43-3.76) | Reference | Reference |
| REGION |  |  |  |  |  |  |
| North East | Symptoms | 265 | 199 (75.09%) |  |  |  |
|  | Diagnosis | 672 | 629 (93.60%) |  | P=0.614 | P=1.000 |
| North West | Symptoms | 4,216 | 3,529 (83.70%) | Reference |  |  |
|  | Diagnosis | 9,295 | 8,631 (92.86%) | 2.98 (2.62-3.40) | P=0.0000 | P < 0.0005 |
| Yorkshire | Symptoms | 820 | 657 (80.12%) |  |  |  |
|  | Diagnosis | 1,799 | 1,635 (90.88%) |  | P=0.002 | P=0.210 |
| East Midlands | Symptoms | 549 | 385 (70.13%) |  |  |  |
|  | Diagnosis | 3,338 | 3,058 (91.61%) |  | P=0.012 | P=1.000 |
| West Midlands | Symptoms | 3,886 | 3,119 (80.26%) |  |  |  |
|  | Diagnosis | 11,274 | 10,502 (93.15%) |  | P=0.037 | P=1.000 |
| East of England | Symptoms | 1,044 | 840 (80.46%) |  |  |  |
|  | Diagnosis | 3,744 | 3,475 (92.82%) |  | P=0.005 | P=0.525 |
| South West | Symptoms | 5,329 | 4,399 (82.55%) |  |  |  |
|  | Diagnosis | 12,933 | 12,048 (93.16%) |  | P=0.001 | P=0.105 |
| South Central | Symptoms | 3,490 | 2,679 (76.76%) |  |  |  |
|  | Diagnosis | 13,105 | 12,145 (92.67%) |  | P=0.076 | P=1.000 |
| London | Symptoms | 5,534 | 3,656 (66.06%) | Reference |  |  |
|  | Diagnosis | 9,026 | 7,929 (87.85%) | 4.14( 3.75-4.57) | Reference | Reference |
| South East Coast | Symptoms | 4,981 | 4,078 (81.87%) | Reference |  |  |
|  | Diagnosis | 7,606 | 6,943 (91.28%) | 2.81 (2.50-3.18) | P=0.0000 | P < 0.0005 |
| DEPRIVATION |  | 102,906 | 90,536 (87.97%) |  |  |  |
| Most deprived | Symptoms | 6,356 | 4,983 (78.40%) |  |  |  |
|  | Diagnosis | 14,652 | 13,446 (91.77%) |  | Reference | Reference |
| Next most deprived | Symptoms | 5,870 | 4,581 (78.04%) |  |  |  |
|  | Diagnosis | 15,094 | 13,978 (92.61%) |  | P=0.008 | P=0.840 |
| Middle | Symptoms | 5,808 | 4,517 (77.77%) |  |  |  |
|  | Diagnosis | 13,412 | 12,352 (92.10%) |  | P=0.046 | P=1.000 |
| Next least deprived | Symptoms | 6,002 | 4,637 (77.26%) |  |  |  |
|  | Diagnosis | 14,986 | 13,728 (91.61%) |  | P=0.081 | P=1.000 |
| Least deprived | Symptoms | 6,078 | 4,823 (79.35%) |  |  |  |
|  | Diagnosis | 14,648 | 13,491 (92.10%) |  | P=0.424 | P=1.000 |
| Depression chronicity | | | | | |  |
| Moderating variable | **Chronicity (years)** | **Nr. of obs. †** | **Receipt of antidepressant N (%)** | **Multivariable analysis**  **OR (95%CI)††** | **Interaction p-value (without adjustment)** | **Bonferroni adjusted p-value** |
| SEX |  |  |  |  |  |  |
| Male | <1 | 9,828 | 7,570(77.02%) |  |  |  |
|  | 1-5 years | 10,958 | 9,580 (87.42%) |  | Reference | Reference |
|  | 6-12 years | 7,395 | 6,612 (89.41%) |  | Reference | Reference |
|  | 13+ years | 7,896 | 7,129 (90.29%) |  | Reference | Reference |
| Female | <1 | 13,024 | 10,443(80.18%) |  |  |  |
|  | 1-5 years | 17,474 | 15,693 (89.81%) |  | P=0.328 | P=1.000 |
|  | 6-12 years | 15,548 | 14,201 (91.34%) |  | P=0.869 | P=1.000 |
|  | 13+ years | 20,783 | 19,308 (92.90%) |  | P=0.016 | P=1.000 |
| AGE |  |  |  |  |  |  |
| 18 to 39 (years) | <1 | 13,351 | 10,579(79.24%) | Reference |  |  |
|  | 1-5 years | 17,229 | 15,306 (88.84%) |  | Reference | Reference |
|  | 6-12 years | 9,582 | 8,663 (90.41%) |  | Reference | Reference |
|  | 13+ years | 3,437 | 3,122 (90.84%) | 2.30(1.92-2.18) | Reference | Reference |
| 40 to 49 (years) | <1 | 3,266 | 2,676(81.94%) |  |  |  |
|  | 1-5 years | 4,571 | 4,196 (91.80%) |  | P=0.028 | P=1.000 |
|  | 6-12 years | 5,558 | 5,115 (92.03%) |  | P=0.595 | P=1.000 |
|  | 13+ years | 7,478 | 6,927 (92.63%) |  | P=0.615 | P=1.000 |
| 50 to 59 (years) | <1 | 2,677 | 2,171(81.10%) |  |  |  |
|  | 1-5 years | 3,409 | 3,078 (90.29%) |  | P=0.411 | P=1.000 |
|  | 6-12 years | 4,274 | 3,922 (91.76%) |  | P=0.234 | P=1.000 |
|  | 13+ years | 8,592 | 8,024 (93.39%) |  | P=0.014 | P=1.000 |
| 60 to 69 (years) | <1 | 1,415 | 1,113(78.66%) |  |  |  |
|  | 1-5 years | 1,546 | 1,358 (87.84%) |  | P=0.834 | P=1.000 |
|  | 6-12 years | 4,274 | 3,922 (91.76%) |  | P=0.234 | P=1.000 |
|  | 13+ years | 8,592 | 8,024 (93.39%) |  | P=0.014 | P=1.000 |
| 70+ (years) | <1 | 2,143 | 1,474(68.78%) | Reference |  |  |
|  | 1-5 years | 1,677 | 1,335 (79.61%) |  | P=0.080 | P=1.000 |
|  | 6-12 years | 1,500 | 1,293 (86.20%) |  | P=0.444 | P=1.000 |
|  | 13+ years | 4,292 | 3,877 (90.33%) | 2.93(2.50-3.44) | P= 0.0000 | P < 0.0005 |
| REGION |  |  |  |  |  |  |
| North East | < 1 | 172 | 137(79.65) |  |  |  |
|  | 1–5 | 271 | 242 (89.30%) |  | P=0.514 | P=1.000 |
|  | 6–12 | 221 | 196 (88.69%) |  | P=0.073 | P=1.000 |
|  | 13+ | 273 | 253 (92.67%) |  | P=0.851 | P=1.000 |
| North West | < 1 | 2,573 | 2,147(83.44%) | Reference |  |  |
|  | 1–5 | 3,504 | 3,161 (90.21%) | 1.87 (1.60-2.19) | P=0.0000 | P < 0.0005 |
|  | 6–12 | 3,180 | 2,876 (90.44%) | 1.86 (1.58-2.19) | P=0.0000 | P < 0.0005 |
|  | 13+ | 4,254 | 3,976 (93.46%) |  | P=0.009 | P=0.945 |
| Yorkshire | < 1 | 727 | 591(81.29%) |  |  |  |
|  | 1–5 | 870 | 767 (88.16%) |  | P=0.008 | P=0.840 |
|  | 6–12 | 516 | 468 (90.70%) |  | P=0.008 | P=0.840 |
|  | 13+ | 506 | 466 (92.09%) |  | P=0.051 | P=1.000 |
| East Midlands | < 1 | 936 | 767(81.94%) |  |  |  |
|  | 1–5 | 1,349 | 1,195 (88.58%) |  | P=0.002 | P=0.210 |
|  | 6–12 | 756 | 695 (91.93%) |  | P=0.014 | P=1.000 |
|  | 13+ | 846 | 786 (92.91%) |  | P=0.015 | P=1.000 |
| West Midlands | < 1 | 3,035 | 2,511(82.73%) | Reference |  |  |
|  | 1–5 | 4,093 | 3,699 (90.37%) |  | P=0.002 | P=0.210 |
|  | 6–12 | 3,415 | 3,121 (91.39%) | 2.21 (1.89-2.59) | P=0.0000 | P < 0.0005 |
|  | 13+ | 4,617 | 4,290 (92.92%) |  | P=0.004 | P=0.420 |
| East of England | < 1 | 937 | 779(83.14%) |  |  |  |
|  | 1–5 | 1,109 | 1,001 (90.26%) |  | P=0.012 | P=1.000 |
|  | 6–12 | 1,117 | 1,025 (91.76%) |  | P=0.006 | P=0.630 |
|  | 13+ | 1,625 | 1,510 (92.92%) |  | P=0.029 | P=1.000 |
| South West | < 1 | 3,448 | 2,846(82.54%) | Reference |  |  |
|  | 1–5 | 5,043 | 4,571 (90.64%) | 2.07 (1.82-2.36) | P=0.006 | P=0.630 |
|  | 6–12 | 4,189 | 3,837 (91.60%) | 2.22 (1.91-2.56) | P=0.0000 | P < 0.0005 |
|  | 13+ | 5,582 | 5,193 (93.03%) | 2.61 (2.24-3.03) | P=0.029 | P=1.000 |
| South Central | < 1 | 3,587 | 2,961(82.55%) | Reference |  |  |
|  | 1–5 | 4,467 | 4,010 (89.77%) | 1.82 (1.60-2.09) | P=0.000 | P < 0.0005 |
|  | 6–12 | 3,691 | 3,390 (91.85%) | 2.13 (1.83-2.48) | P=0.000 | P < 0.0005 |
|  | 13+ | 4,850 | 4,463 (92.02%) | 2.16 (1.86-2.51) | P=0.000 | P < 0.0005 |
| London | < 1 | 3,986 | 2,603(65.30%) | Reference |  |  |
|  | 1–5 | 4,163 | 3,435 (82.51%) | 2.62(2.35-2.93) | Reference | Reference |
|  | 6–12 | 3,216 | 2,764 (85.95%) | 3.47(3.06-3.94) | Reference | Reference |
|  | 13+ | 3,195 | 2,783 (87.10%) | 4.18(3.66-4.77) | Reference | Reference |
| South East Coast | < 1 | 3,451 | 2,671(77.40%) |  |  |  |
|  | 1–5 | 3,563 | 3,192 (89.59%) |  | P=0.949 | P=1.000 |
|  | 6–12 | 2,642 | 2,441 (92.39%) |  | P=0.915 | P=1.000 |
|  | 13+ | 2,931 | 2,717 (92.70%) |  | P=0.897 | P=1.000 |
| DEPRIVATION |  | 102,906 | 90,536(87.97%) |  |  |  |
| Most deprived | < 1 | 4,939 | 3,835(77.65%) |  |  |  |
|  | 1–5 | 5,579 | 4,977 (89.21%) |  | Reference | Reference |
|  | 6–12 | 4,438 | 4,068 (91.66%) |  | Reference | Reference |
|  | 13+ | 6,052 | 5,549 (91.69%) |  | Reference | Reference |
| Next most deprived | < 1 | 4,695 | 3,753(79.94%) |  |  |  |
|  | 1–5 | 5,701 | 5,107 (89.58%) |  | P=0.152 | P=1.000 |
|  | 6–12 | 4,573 | 4,146 (90.66%) |  | P=0.002 | P=0.210 |
|  | 13+ | 5,995 | 5,553 (92.63%) |  | P=0.898 | P=1.000 |
| Middle | < 1 | 4,267 | 3,325(77.92%) |  |  |  |
|  | 1–5 | 5,206 | 4,599 (88.34%) |  | P=0.128 | P=1.000 |
|  | 6–12 | 4,250 | 3,868 (91.01%) |  | P=0.332 | P=1.000 |
|  | 13+ | 5,497 | 5,077 (92.36%) |  | P=0.542 | P=1.000 |
| Next least deprived | < 1 | 4,788 | 3,789(79.14%) |  |  |  |
|  | 1–5 | 5,998 | 5,288 (88.16%) |  | P=0.018 | P=1.000 |
|  | 6–12 | 4,638 | 4,176 (90.04%) |  | P=0.005 | P=0.525 |
|  | 13+ | 5,564 | 5,112 (91.88%) |  | P=0.040 | P=1.000 |
| Least deprived | < 1 | 4,163 | 3,311(79.53%) |  |  |  |
|  | 1–5 | 5,948 | 5,302 (89.14%) |  | P=0.149 | P=1.000 |
|  | 6–12 | 5,044 | 4,555 (90.31%) |  | P=0.024 | P=1.000 |
|  | 13+ | 5,571 | 5,146 (92.37%) |  | P=0.059 | P=1.000 |
|  | **Fit note** | | | | |  |
| Moderating variable | **Fit note status** | **Nr. of obs. †** | **Receipt of antidepressant N (%)** | **Multivariable analysis**  **OR (95%CI)††** | **Interaction p-value (without adjustment)** | **Bonferroni adjusted p-value** |
| Sex |  |  |  |  |  |  |
| Males | Not received | 26,868 | 22,712(84.53%) |  |  |  |
|  | Received | 9,209 | 8,179 (88.82%) |  | Reference | Reference |
| Females | Not received | 51,930 | 46,037(88.65%) |  |  |  |
|  | Received | 14,899 | 13,608(91.33%) |  | P=0.405 | P=1.000 |
| AGE |  |  |  |  |  |  |
| 18 to 29 (years) | Not received | 32,541 | 27,826 (85.51%) |  |  |  |
|  | Received | 11,058 | 9,844 (89.02%) |  | Reference | Reference |
| 40 to 49 (years) | Not received | 15,095 | 13,616 (90.20%) |  |  |  |
|  | Received | 5,778 | 5,298 (91.69%) |  | P=0.009 | P=0.945 |
| 50 to 59 (years) | Not received | 13,469 | 12,149 (90.20%) |  |  |  |
|  | Received | 5,483 | 5,046 (92.03%) |  | P=0.114 | P=1.000 |
| 60 to 69 (years) | Not received | 8,168 | 7,254 (88.81%) |  |  |  |
|  | Received | 1,702 | 1,524 (89.54%) |  | P=0.008 | P=0.840 |
| 70+ (years) | Not received | 9,525 | 7,904 (82.98%) |  |  |  |
|  | Received | 87 | 75 (86.21%) |  | P=0.873 | P=1.000 |
| ETHNICITY |  |  |  |  |  |  |
| Minority | Not received | 4,536 | 3,364(74.16%) | Reference |  |  |
|  | Received | 2,098 | 1,755 (84%) | 1.67(1.47-1.97) | P=0.0000 | P < 0.0005 |
| Majority | Not received | 74,262 | 65,385(88.05%) | Reference |  |  |
|  | Received | 22,010 | 20,032 (91.01%) | 1.27(1.21-1.35) | Reference | Reference |
| REGION |  |  |  |  |  |  |
| North East | Not received | 727 | 638 (87.76%) |  |  |  |
|  | Received | 210 | 190 (90.48%) |  | P=0.174 | P=1.000 |
| North West | Not received | 10,229 | 9,172 (89.67%) | Reference |  |  |
|  | Received | 3,282 | 2,988 (91.04%) | **1.14 (0.99-1.32)** | P=0.0000 | P < 0.0005 |
| Yorkshire | Not received | 1,744 | 1,516 (86.93%) |  |  |  |
|  | Received | 875 | 776 (88.69%) |  | P=0.007 | P=0.735 |
| East Midlands | Not received | 2,851 | 2,504 (87.83%) |  |  |  |
|  | Received | 1,036 | 939 (90.64%) |  | P=0.005 | P=0.525 |
| West Midlands | Not received | 11,103 | 9,902 (89.18%) |  |  |  |
|  | Received | 4,057 | 3,719 (91.67%) |  | P=0.004 | P=0.420 |
| East of England | Not received | 3,551 | 3,177 (89.47%) |  |  |  |
|  | Received | 1,237 | 1,138 (92.00%) |  | P=0.060 | P=1.000 |
| South West | Not received | 13,645 | 12,253 (89.80%) | Reference |  |  |
|  | Received | 4,617 | 4,194 (90.84%) | **1.12 (0.99-1.27)** | P=0.0000 | P < 0.0005 |
| South Central | Not received | 12,634 | 11,181 (88.50%) | Reference |  |  |
|  | Received | 3,961 | 3,643 (91.97%) | **1.31 (1.14-1.50)** | P=0.0000 | P<0.0005 |
| London | Not received | 11,523 | 8,996 (78.07%) | Reference |  |  |
|  | Received | 3,037 | 2,589 (85.25%) | 1.62(1.44-1.83) | Reference | Reference |
| South East Coast | Not received | 10,791 | 9,410 (87.20%) |  |  |  |
|  | Received | 1,796 | 1,611 (89.70%) |  | P=0.004 | P=0.420 |
| DEPRIVATION |  |  |  |  |  |  |
| Most deprived | Not received | 17,119 | 14,898 (87.03%) |  |  |  |
|  | Received | 3,889 | 3,531 (90.79%) |  | Reference | Reference |
| Next most deprived | Not received | 16,476 | 14,484 (87.91%) |  |  |  |
|  | Received | 4,488 | 4,075 (90.80%) |  | P=0.898 | P=1.000 |
| Middle | Not received | 14,923 | 12,973 (86.93%) |  |  |  |
|  | Received | 4,297 | 3,896 (90.67%) |  | P=0.211 | P=1.000 |
| Next least deprived | Not received | 15,522 | 13,427 (86.50%) |  |  |  |
|  | Received | 5,466 | 4,938 (90.34%) |  | P=0.099 | P=1.000 |
| Least deprived | Not received | 14,758 | 12,967 (87.86%) |  |  |  |
|  | Received | 5,968 | 5,347 (89.59%) |  | P=0.329 | P=1.000 |
| † Number of observations.  †† Odds ratio (OR) with 95% confidence interval (CI): The analysis was adjusted for the association between depression diagnosis and receipt of antidepressant adjusted for age, sex, ethnicity, Index of Multiple Deprivation, and region (removing the variable for which the subgroup analyses were stratified by). Subgroup analyses were only performed when the Bonferroni corrected interaction test met the significance threshold of p < 0.05. A total of 105 interaction tests were conducted, resulting in a corrected significance threshold of α = 0.0005 (0.05 ÷ 105).  *Age 18 to 29 and 30to 39 were combined to avoid empty cells in the duration-by-age interaction and ensure stable model estimation. | | | | | | |

**Supplementary file G - Sensitivity Analysis of the Association Between Three Exposures and Antidepressant Prescription Under Different Methods of Handling Missing Ethnicity Data**

| **Exposure** | **Original analysis**  **OR (95%CI)†** | **Complete case analysis excluding missing data**  **OR (95%CI)†** | **Analysis with missing ethnicity as separate category**  **OR (95%CI)†** |
| --- | --- | --- | --- |
| **Number of observations** | 102,906 | 64,487 | 102,906 |
| **Depression diagnosis**  Diagnosis recorded  Symptoms only recorded | 3.71 (3.55-3.88)  Reference | 3.87 (3.66-4.09)  Reference | 3.72 (3.56-3.88)  Reference |
| **Duration of depression**  < 1 year  1-5 years  6-12 years  13+ years | Reference  2.15 (2.04-2.26)  2.48 (2.35-2.63)  2.91 (2.75-3.09) | Reference  2.19 (2.05-2.33)  2.56 (2.38-2.75)  3.03 (2.81-3.27) | Reference  2.14 (2.04-2.26)  2.48 (2.34-2.63)  2.92 (2.76-3.10) |
| **Functional impairment**  Fit note  No fit note | 1.32 (1.25-1.40)  Reference | 1.37 (1.28-1.46)  Reference | 1.30 (1.24-1.37)  Reference |
| † Odds ratio (OR) with 95% confidence interval (CI). †† The original analysis is a multivariable analysis adjusting for age, sex, ethnicity, IMD, and region. | | | |
